# Exploring university students’ perceptions and experiences of digital mental health implementation: An abductive thematic analysis

**DOI:** 10.64898/2026.12.17.26370723

**Authors:** L. Ryan, A. O’Mahony-Sinnott, A. Madrid-Cagigal, C. Gavin, C. Ryan, C. Fitzgerald, S. O’Connell, T. Fox, R. Murphy, S. Anand-Vembar, D. McEvoy, A.J. Gallant, Y. Kartalova-O’Doherty, O. Longe, D. O’Keeffe, C. Sweeney, C. Healy, D. Mongan, C. Wilson, J.P. Lyne, K. O’Connor, L. Doyle, B. Keogh, S. Burke, C. McDonald, A. Higgins, M. Cannon, D. Cotter, C.D. Darker, G. Donohoe

## Abstract

**Background:** Higher education institutions have adopted digital mental health innovations (DMHIs) to address growing student demand for mental health support. However, real-world uptake remains low, and the student perspective is largely absent from implementation decision-making. This study explored student perceptions of DMHI implementation in higher education using Togetherall, an anonymous, clinically moderated online platform offering peer support and self-guided resources, as a case study.

**Method:** Semi-structured interviews were conducted with students from two Irish higher education institutions. The interview guide was informed by the updated Consolidated Framework for Implementation Research (CFIR 2.0). Data were analysed using abductive thematic analysis, with subthemes organised within CFIR 2.0 domains. Patient and Public Involvement (PPI) collaborators were embedded within the research team.

**Results:** Ten subthemes organised across four CFIR 2.0 domains captured participants’ perceptions of implementation. Key facilitators were university endorsement, which encouraged initial trial, and self-guided psychoeducational resources, which participants valued once discovered. Key barriers included limited awareness of available supports, reflecting communication methods not aligned with students’ daily routines. A discrepancy between how the platform was promoted and the features participants valued was also a barrier, as were the perceived emotional demands of online peer support, including responding to others and exposure to negative content. Participants made several suggestions to optimise implementation, with a focus on how and when DMHIs are promoted.

**Conclusions:** Barriers to DMHI implementation in higher education related primarily to discoverability, institutional communication strategies, platform promotion, and the psychological safety of peer interaction, rather than resource quality. Implementation may benefit from campus-wide dissemination, communication aligned with students’ daily routines, and promotion that reflects the full range of platform features, with student lived experience central to informing implementation strategy from the outset.

**Author Summary:** Digital mental health innovations are online tools, for example apps and platforms, that offer mental health support. Universities increasingly provide them to meet growing student demand for support. Much research has focused on the efficacy of these tools. Less attention has been given to their implementation, meaning how they are introduced, promoted and used in practice. Here, we explored student perceptions of the implementation of Togetherall, an anonymous, clinically moderated online platform offering peer support and self-guided resources, within higher education. We found that university endorsement gave the platform credibility and encouraged students to try it. However, awareness and discoverability were low because institutional communication did not align with students’ daily touchpoints, and students were unsure how to access the platform or what it offered. We also found that although promotion centered on the peer support community, students valued its self-guided resources more. Responding to others online also carried an emotional cost that discouraged some students from continuing to use it. Our study provides new insights into how universities introduce and promote digital mental health tools, and suggests that students’ accounts can help identify how they should be implemented.

## 1 Introduction

International survey data indicates that approximately one in three university students experience a diagnosable mental health condition annually [1]. In Ireland for example, a cross-sectional analysis of 5,201 students across 13 higher education institutions found that 19.1% of respondents experienced pronounced symptoms of depression, and 20.7% reported corresponding levels of anxiety [2]. Students seeking support also report navigating complex intake processes, encountering delayed responses, and accessing services poorly adapted to a digitally native population [3,4]. As traditional university counselling services face demand that exceeds existing operational capacity [5], higher education institutions have increasingly adopted digital mental health innovations (DMHIs) to increase available supports. These technologies range from self-guided psychoeducational apps and digital cognitive behavioural therapy (CBT) to clinically moderated online peer-support platforms. They extend access beyond standard clinical hours and alleviate waiting list pressures [6], offering a potential means of addressing the access barriers students report within traditional services [7].

Meta-analytic evidence demonstrates that DMHIs can reduce symptoms of depression and anxiety among university students [8,9]. However, trial efficacy has not translated into sustained real-world engagement. Student adoption is frequently characterised by rapid attrition, short-term use during periods of acute academic stress, and low longer-term uptake [10]. Individual-level barriers to engagement include privacy concerns, restrictive cost structures, mental health self-stigma, and apprehension regarding negative online interactions [8,11–13]. Conversely, platforms affiliated with trusted institutional sources and those incorporating active moderation are consistently identified as promoting credibility and perceived safety [14,15]. These considerations are particularly relevant to online peer-support platforms, where the quality of peer interaction can shape user experience both positively and negatively [12,15]. Qualitative evidence applying the Theoretical Domains Framework [TDF; 16] found that students valued digital tools as initial entry points during peak stress [17]. Yet, sustained engagement remained constrained by systemic barriers, including low campus visibility and limited integration into formal care pathways. Overall, the existing literature has predominantly evaluated digital tools at the level of individual acceptability, leaving a gap in understanding of how current implementation efforts support intervention reach and real-world adoption.

Implementation research indicates that delivery strategies influence the reach of DMHIs. Delivering digital tools through a single institutional department is associated with lower overall uptake compared to population-wide dissemination strategies [18]. Survey evidence reported that student awareness of available digital supports across 23 US universities (*N* = 479) remained low, even among those reportedly struggling to access offline care [19]. This suggests that limited uptake may reflect how these tools are implemented and promoted, rather than a lack of need among students. Despite this, the student perspective remains largely absent from implementation decision-making. Systematic review evidence demonstrates a persistent lack of implementation-guided studies addressing how DMHI should be adapted and rolled out within university settings from the perspective of those they impact [18]. Where student perspectives on implementation have been explored, this has largely occurred within trial contexts or in relation to a single intervention [20,21], rather than the real-world rollout of tools already embedded within institutions. This is a key limitation, as institutional readiness and user acceptability are increasingly considered inseparable determinants of sustainable adoption [21,22].

The SMArT-IE (Student Mental heAlth Technologies - Implementation & Evaluation) project aims to evaluate the implementation of DMHIs for third-level students in Ireland, with the goal of developing an implementation blueprint for their sustainable integration within university settings. The blueprint draws on the perspectives of key institutional and policy stakeholders, intermediary stakeholders responsible for implementing DMHIs in universities across Ireland, and students as innovation recipients. The current study addresses the student perspective.

The Consolidated Framework for Implementation Research (CFIR) is an established determinant framework for identifying the contextual factors that influence implementation [23]. The updated CFIR 2.0 organises these across five domains: the innovation, outer setting, inner setting, individuals and implementation process. It also centres the Innovation Recipient construct within the Individuals domain, emphasising that sustainable implementation requires an understanding of recipient needs and preferences alongside institutional workflows [23]. This supports capturing recipient-level determinants and incorporating student lived experience into implementation strategy design [14,22].

### The present study

Using CFIR 2.0, this study explored student perceptions of DMHI implementation in Irish higher education settings, to identify student-informed determinants and suggestions to support future implementation efforts. Togetherall, an internationally implemented, anonymous, clinically moderated online platform offering peer support and self-guided resources, which is available across a number of Irish higher education institutions, was the innovation in this case study of real-world implementation.

## 2 Method

This study was reported in accordance with the Consolidated Criteria for Reporting Qualitative Research (COREQ) checklist [24] (S1 File). To enhance the quality of the reporting of Patient and Public Involvement (PPI) in the research, the Guidance for Reporting Involvement of Patients and the Public (GRIPP2) checklist [25,26] was followed (S2 File). Ethical approval for the wider SMArT-IE project, which involved qualitative data collection with stakeholders, including students, was granted by the University of Galway Research Ethics Committee (REF: 2024.12.028). The study was conducted in line with the Declaration of Helsinki (2024) and all participants provided informed consent prior to taking part in the research.

### 2.1 Innovation context

Togetherall is an online anonymous peer-support platform providing 24/7 access to users (https://togetherall.com/en-ie).The platform features peer-to-peer discussion spaces called the Wall, self-guided psychoeducational resources that can be browsed by category, self-assessments, behaviour change tools (goal setting) and interactive journaling. Clinical safety and risk management are maintained through continuous, active moderation by licensed mental health professionals called Wall Guides. The platform was made available through University counselling services across higher education institutions in Ireland from 2022. University students registered free of charge using their institutional email addresses.

### 2.2 Study design

A qualitative inquiry underpinned by a pragmatic analytic approach [27] guided the research. Pragmatism evaluates knowledge based on its practical implications [28], making it well-suited for implementation research [29]. Reflecting this emphasis on practical, actionable knowledge, we used abductive thematic analysis which avoids strict adherence to purely inductive or deductive methods; instead, it enables parallel engagement with empirical data and existing theoretical frameworks to identify the most actionable explanation for a phenomenon [27]. This approach allowed participants’ accounts to remain central to theme generation while using the updated CFIR 2.0 [23] to theorise implementation determinants.

#### 2.2.1 Research team and PPI integration

A core feature of the study’s design is the meaningful embedding of PPI collaborators with lived experience expertise throughout the research process rather than at a later consultative stage [30]. The interdisciplinary core research team comprised three psychologists with expertise in qualitative research methods and two PPI collaborators. Our PPI collaborators brought dual expertise to the research, combining lived experience with backgrounds in mental health services research and mental health recovery education. All subsequent references to the research team in the manuscript hereafter reflect this composition.

To facilitate active PPI collaboration, the study was designed to enable PPI team members to engage directly and immediately with the raw data [31]. Full transcripts, rather than researcher-generated summaries or predefined coding matrices, served as the primary working documents, and all team members, including PPI collaborators, recorded interpretations directly onto Microsoft Word files. This adapted a core pragmatic principle from rapid qualitative analysis [32], specifically, the avoidance of specialised qualitative data analysis software in favour of accessible tools (i.e., Microsoft Word) that preserve direct links to source data [31]. PPI collaborators took part in the reflexive team discussions described in Section 2.5, ensuring they engaged with participants’ accounts throughout the analysis rather than with a pre-interpreted layer of the data.

### 2.3 Participant recruitment

A purposive and self-selection sampling strategy was used to recruit university students between 3^rd^ October 2025 and March 12^th^ 2026 to align with the academic semesters. Recruitment was national in scope, using a targeted social media campaign (LinkedIn, Instagram) and the research team’s professional networks, alongside physical campus posters and recruitment slides presented during lectures at two participating institutions. Interested individuals contacted the research team and received detailed information regarding the study. They then provided written informed consent electronically via a Qualtrics online consent form to participate. Consent was reaffirmed at the start of each interview, and participants’ understanding of data storage and confidentiality was checked at its close (S3). Participants were eligible if they were students enrolled in an Irish higher education institution who were aware of Togetherall. Awareness was defined broadly to include recognition of the platform’s name or exposure to its promotion, reflecting the study’s focus on how students come to know of and access digital mental health supports. All participants engaged with the platform before interview to establish baseline familiarity.

Sample size was determined using the concept of information power [33], whereby rich, meaningful data was prioritised over number of respondents [34]. Given the focused research aim, the specificity of the sample and the application of an established theoretical framework, an *N* of 11 provided sufficient information power to explore the phenomenon of interest [33]. Participant checking was not conducted given the interpretative role of the researchers in data analysis and the potential for participants’ perspectives to change over time [34]. Participation was voluntary, there was no compensation for taking part and there was no prior relationships. No participants dropped out of the study.

### 2.4 Data collection

Semi-structured interviews were conducted online via Zoom video conferencing software or in-person based on participants’ preference between November 2025 and March 2026. Interviews lasted 29 - 42 mins (*M* = 35.2). An interview guide (S3 File) informed by the CFIR 2.0 [23] and the broader literature guided the discussions. The guide was piloted in advance of the interviews and iteratively refined to ensure clarity and relevance to the research question. The guide was used adaptively to facilitate a conversational flow exploring students’ perspectives on the implementation of DMHIs in university settings, with open ended questions and probes following participants accounts [35]. One author (LR) conducted the interviews for consistency. Field notes were taken to contextualise the authors’ initial observations and interpretations. All interviews were audio-recorded with the participants’ consent and transcribed verbatim. The transcripts were anonymised to protect participants’ privacy and formatted in Microsoft Word to support collaborative team analysis.

### 2.5 Data analysis

Data were analysed following an abductive thematic analysis approach [27] that incorporated selected principles of rapid qualitative analysis [32]. The research team collectively familiarised themselves with the transcripts. Initial patterns and interpretations were recorded directly onto transcript documents to preserve traceability to the empirical data [31]. Through the mechanism of reflexive team discussions [36], the preliminary annotations were synthesised and then organised into narrative summaries that contextualised patterns identified across the dataset to form candidate themes. The next analytical step involved mapping and interpretation, progressing the candidate themes to a more theoretical understanding of the data. To achieve this, the initial themes were theorised abductively through the lens of the CFIR 2.0 constructs to evaluate their alignment with established implementation determinants [29,31]. Themes were reconstituted into subthemes and organised within the relevant CFIR 2.0 domains. In keeping with an abductive approach, where an empirical insight did not map cleanly to an existing CFIR 2.0 construct, it was retained and reported as a distinct finding to extend our understanding of the implementation context [27]. This iterative process supported the rigour and trustworthiness of the analysis [34] and yielded the final thematic structure addressing the study’s research question, summarised in the Results.

## 3 Results

Eleven participants from two Irish higher education institutions took part in the research. Participants were aged 18 - 24 years (*n* = 10) or 25 - 34 years (*n* = 1), and were predominantly White Irish (*n* = 9) and female (*n* = 8).Disciplines represented included Social Sciences (*n* = 6), Health Sciences (*n* = 2), Science and Technology (*n* = 2), and Early Childhood Education (*n* = 1). Academic stage ranged from undergraduate (*n* = 7) and postgraduate diploma (*n* = 2) to Master’s (*n* = 2) level of study. Ten subthemes outlining barriers and facilitators to implementing DMHI were generated from the data and organised within four CFIR 2.0 domains: Innovation, Inner Setting, Individuals, and Implementation Process. See S1 Table for the definitions of the domains and constructs reported in this study. **Table 1** summarises the subthemes and the CFIR 2.0 constructs they map to. No subthemes are reported within the Outer Setting domain. Although the interview guide included prompts on external influences, participants’ accounts focused on the platform and their university environment. Wider contextual factors were not discussed in sufficient depth to support a theme. The findings are presented below with illustrative quotations to contextualise participants’ perspectives on the implementation of DMHIs in university settings.

**Table 1.** Summary of findings mapped to CFIR 2.0 domains and constructs.

| **CFIR 2.0 Domain** | **Subtheme** | **CFIR 2.0 Construct** | **Barriers and Facilitators** | **Summary of Findings and Participant-Suggested Strategies** |
|---|---|---|---|---|
| **3.1 Innovation** | **3.1.1 Perceived Trustworthiness** | Innovation Source; Innovation Design | Both | Institutional endorsements and free access reduce perceived risk for first-time users. Clinical moderation builds trust, but lack of awareness of this governance, alongside privacy and digital footprint concerns, creates reservations. |
|  | **3.1.2 Perceived Identity and Positioning** | Innovation Relative Advantage; Innovation Design | Both | Participants valued features such as journaling and goal setting more highly than peer support, which was the platform's featured offering. This highlights an opportunity to better align the platform's positioning with the breadth of its functionality and the varied expectations of users. |
|  | **3.1.3 Capacity to Curate Content** | Innovation Adaptability | Both | Category filtering allows students to target relevant topics and avoid triggers. Unfiltered wall content focused on serious illness can alienate first-time users managing everyday distress. |
| **3.2 Inner Setting** | **3.2.1 Awareness of the Platform** | Communications | Barrier | Limited awareness of the platform was identified as a key opportunity for improving uptake. Participants who became familiar with the platform recognised the value of its features, suggesting that the main challenge lies in ensuring students know the platform exists and understand what it offers. |
|  | **3.2.2 General Mental Health Literacy** | Culture; Communications | Barrier | Many students remain unaware of the mental health and well-being resources on offer. Broad, proactive outreach is needed so students seek help early rather than in moments of acute crisis. |
|  | **3.2.3 Awareness of Access Routes** | Communications | Barrier | Awareness of the platform needs to be supported by clear guidance on how to access it. Strengthening signposting between the platform and campus counselling services could help create more connected support pathways, ensuring students are aware of the range of available options and how to navigate between them. |
| **3.3 Individuals Domain** | **3.3.1 Perceived Emotional Burden** | *Extension:* Recipient Emotional and Social Burden | Barrier | Exposure to negative Wall content, including posts describing suicidal ideation, creates emotional fatigue. Unreciprocated posts and feeling compelled to support others drive disengagement. |
|  | **3.3.2 Beliefs and Help-Seeking** | Innovation Recipient: Need<br>*Extension:* Recipient Beliefs about Eligibility Thresholds | Barrier | Students hold implicit thresholds about being "low enough" to use services, viewing support as crisis-driven rather than preventive. Digital tools are seen as secondary to in-person care. |
| **3.4 Implementation Process** | **3.4.1 Communication Channels** | Tailoring Strategies | Both | Participants highlighted an opportunity to make email communications more engaging and ensure information about available supports is more prominent and easily accessible. The Learning Management System, lecture callouts, and high-visibility campus screens are preferred touchpoints. |
|  | **3.4.2 Strategic and Sustained Promotion** | Engaging: Innovation Recipients; Engaging: Innovation Deliverers | Both | Cluttered posters and information front-loaded at orientation fail to maintain awareness. Sustained, year-round promotion in high-dwell locations (e.g., health unit waiting rooms) is needed. |

*Note:* Barriers and facilitators reflect students' perceptions of each determinant; no implementation outcomes were measured. Facilitators in **3.4** reflect strategies suggested by participants.

### 3.1 Innovation

Within the Innovation domain (the DMHI being implemented), participants evaluated how the platform presented itself and what it delivered. Three subthemes were identified within this domain, reflecting students’ perceptions of the innovation’s implementation determinants. This included its perceived trustworthiness, perceived identity and positioning, and the capacity to curate content.

#### 3.1.1 Perceived trustworthiness

Participants identified several factors related to the platform and access model that supported initial trust in using the platform. Endorsements from trusted institutional sources and free access provided by the university lowered the perceived risk associated with initial trialability, encouraging students to explore the resource: “*It’s free [Togetherall] within the college… there’s no harm in looking at it*” (P7). Awareness of the platform’s clinical and psychological governance varied among participants. Where students were aware that the platform was clinically moderated, this was perceived as a key design strength that reinforced its credibility: “*That’s a huge strength of Togetherall, the psychologist behind it. That’s probably something they should advertise more” (P5).* However, most participants reported being initially unaware of this clinical oversight, suggesting a need for targeted messaging during implementation to highlight the platforms professional backing to increase trust.

Participants described some reservations regarding safety and privacy upon engaging with the platform. A general reluctance to disclose personal information online was linked to uncertainty around data privacy, suggesting a need for increased transparency around how student data is used and stored. A related concern was raised about the digital footprint associated with features such as online journaling: “*I guess people would not like that […] people would be conscious of the digital footprint of putting a journal online”(P5)*.

The anonymity aspect of the platform presented a complex implementation determinant. Some participants valued its protective quality, while others were concerned that anonymity prevented proactive intervention for some users. Additionally, some raised concerns for the potential for online bullying. Participants suggested that visible confirmation that comments are moderated would help them feel safer and more comfortable using the platform.

> *A way to let someone know […] that the comments are moderated […] that they’re not going to get any sort of [sic] judgement […] just a little pop up, being like [sic], your comments are filtered, to feel it’d be a bit more safer of a space (P9).*

#### 3.1.2 Perceived identity and positioning

There was uncertainty reported among most participants around what the platform was actually for and how it could be used to support their mental well-being. There was an expectation among participants that Togetherall functioned primarily as an active peer support platform. However, upon entry, they perceived a lack of community, which was attributed in part to the platform feeling clinical rather than personal: “*There’s no real sense of community. It feels like a whole bunch of students in the waiting room waiting for an adult to come”(P1)*.

This sentiment was reinforced by a perceived lack of reciprocity within posts and comments, with participants describing a pattern of students posting and then leaving rather than engaging in ongoing interactions: “*It seems to be more of a people going on saying their piece and logging off, not contributing to other people’s stuff”(P4).* Participants described feeling that the platform’s Wall Guide feature responded generically which was seen to amplify this reported sense of an impersonal quality, leading participants to feel they were *“talking to a bot”*. Similarly, the use of terminology to describe the platform were reported to generate expectations such as those of a helpline, that participants perceived the service did not meet: “*When I see ’twenty-four-seven peer support,’ I’ll probably think of, like, a helpline”(P11)*.

Participants observed that presenting the platform primarily as an online peer support community, a role it was not perceived to fulfil, risked students disengaging before they discovered its other features: “*I’m curious about [its] identity. Are you a support tool? Are you a community? Are you a triage place? … Don’t pretend to be a community if you’re not”(P1).* For example, participants described features such as journaling and goal setting that they really valued once discovered. These features were reportedly less visible initially due to the platform’s peer support framing. Participants suggested that the platform’s positioning should better reflect the full breadth of its offering and the features they found most useful.

> *There are a lot of useful tools for just using yourself, whereas the kind of advertisement about it is all about peer support. Which, if someone’s not interested in that, then they just immediately brush it off, whereas the tools could be more useful for them. [P3]*

#### 3.1.3 Capacity to curate content

The ability to customise content perceived as relevant was highlighted as an important design feature influencing sustained engagement. Participants spoke positively of existing category filters which allowed them to select specific topics that were relatable to their own lived experiences. Participants described the filtering function as allowing them to seek out relevant support while avoiding content related to personal triggers: “*The filtering of categories I thought was really good. You can target school related stuff instead of reading things about body image, if that was a trigger for you, you can filter out of that”(P9).* In contrast, participants reported that encountering unfiltered, uncurated wall content was unhelpful and served as a barrier to adoption. First time users who encountered content that felt irrelevant tended to disengage and concluded the innovation was unsuitable for their needs: “*If you are logging in, just giving it a go and you saw something on there [the wall] that’s completely unrelatable, you’ll be like, this obviously isn’t for me”(P5)*.

Additionally, participants noted a related barrier to uptake was the perception of content was as disproportionately focused on discussions of specific clinical diagnoses, which some participants reported risked alienating those seeking support for everyday student stressors: “*I think the bulk of it was more people talking about their specific diagnosis and their specific problems related to their illness… there should be space for both”(P4).* To optimise initial user experience, participants recommended integrating contextual filtering prior to entering the wall itself, to ensure the platform immediately presents content tailored to the students individual needs: “*It should be[the wall] more curated to be relatable to what you’re likely to be going through as a college student”(P10)*.

### 3.2 Inner setting

Within the Inner Setting domain (the university context in which the platform was implemented), participants highlighted the role of the university environment in generating structural awareness, building foundational mental health literacy and establishing clear pathways to support digital tool uptake.

#### 3.2.1 Awareness of the platform

A recurring theme within the Inner Setting was the opportunity to strengthen awareness and visibility of the platform and wider institutional digital mental health offerings. Some participants indicated that they had limited prior knowledge of the support available, as illustrated by one participant’s comment: *“I wouldn’t be aware of any real specific mental health stuff online […] I didn’t have a notion of what it [Togetherall] was”(P7)*.

Where participants reported recognising the platform’s brand name, they frequently lacked functional understanding until independently investigating the resource: *“I have heard of Togetherall, but I didn’t know what it was until I looked it up. I started college in 2022, and this is the first time I’ve heard of it”(P2)*.

Participants described specific features as highly valuable once discovered, including embedded mental health courses, reflective journaling, and goal setting tools. This suggested the barrier was one of low discoverability rather than dissatisfaction with the quality of what was on offer: *“I really liked the journaling and the goal setting tasks integrated into it, instead of having to do it separately, you can have it all in one area”(P9).* Participants proposed suggestions to improve awareness grounded in this observation, recommending leveraging existing institutional communication structures. Specifically, participants suggested adopting high-visibility campaign models currently used by the university to other health initiatives to drive comparable uptake.

> *I suppose visibility, just making people aware of it because I wasn’t aware of it, make people aware of it, like consent week or STD screening, you’d get more uptake (P7).*

#### 3.2.2 General mental health literacy

A related but distinct theme highlighted an opportunity to further strengthen students’ baseline mental health literacy within this sample. Participants reported a need for more basic information regarding mental health support systems generally, characterising this knowledge gap as an institutional failure in health promotion rather than an issue specific to Togetherall: *“I think probably just there is a lot of things in place already, but people just aren’t aware of it, so if people feel that there isn’t a lot of supports, they probably just don’t know what supports are available, so probably just work on that side of things first.”(P6).*Participants emphasised that proactive, university-led information dissemination could perform a preventive function, indicating that greater awareness of offerings could act as a form of early intervention before a crisis point is reached: *“There needs to be an intervention before somebody’s in crisis, I think the improvement of these kind of platforms and getting more information [in general] out there should help with that”(P4)*.

#### 3.2.3 Awareness of access routes

Participants highlighted the importance of complementing awareness of available resources with clear, practical guidance on how to access and engage with them. Uncertainty around access pathways emerged as a barrier to uptake, even among those who found the platform straightforward to navigate once they had successfully accessed it:*“This is such an easily accessible resource [Togetherall] that most students, well, certainly most students don’t know how to access. If they have to go through counselling service to get this, to find it, they won’t ever get to it”(P9).* Participants suggested that establishing bi-directional workflows between the platform and existing university infrastructure could help address this gap. Specifically, explicitly signposting traditional university counselling services within Togetherall was suggested as a mechanism to support students to navigate blended care pathways or to prompt seeking further support, if required: *“If you went on this Togetherall, and then you saw the counselling service, and you’re like, oh, that’s how I can get help”(P10)*.

### 3.3 Individuals domain

Within the Individuals domain (the characteristics, beliefs and experiences of the students receiving the innovation), participants reported their emotional responses to engaging with digital mental health offerings and their broader assumptions regarding mental health support. Findings within this domain extended beyond existing CFIR 2.0 constructs to capture how individual attributes influence engagement with digital supports and general help-seeking behaviours.

#### 3.3.1 Perceived emotional burden

Whereas the curation concerns in Section 3.1.3 related to the relevance of wall content, participants here described its emotional impact. A majority of participants acknowledged the potential value in online peer-support where it offered the opportunity to engage with others with similar lived experiences. However, the positive aspects were frequently reported alongside the perceived impact of consistently encountering negative content on the wall.

> *A lot of the posts are just a lot of negativity, and sometimes it is good to hear people in similar situations and hear how they are getting on, feel less alone, but sometimes it can make you feel a bit worse when you’re just reading this constant negative information […] that’s the main weakness for me (P4)*

One participant explicitly named this as their reason for disengaging from the platform, while others described a heavy, oppressive quality to the wall that made engagement feel draining rather than supportive: *“It’s really heavy to see what people in your same position are going through […] it’s very serious, I think, I guess on there, it’s just kind of, like, doom!, doom!, doom!”(P5).* A related concern was the perceived impact of content depicting suicidal ideation, particularly for vulnerable users: *“The negative stuff kind of seems more… intense than the positive things, nearly. Like, the positive thing might be like [sic] Have a great day today, which is lovely, but then the negative thing, like, someone might have drawn, like, a picture of them drowning, and be like ’I can’t go on’. That’s just… it’s way more impactful than, like a positive quote, you know? Like, that would kind of stick with you out of the two”* (P8).

Emotional burden also extended to the platform’s social dynamics. Participants reported that a lack of response to a self-authored post was demoralising and discouraged further engagement, contributing to a pattern of one-directional posting rather than genuine reciprocal interaction.

> *You get little to no replies when you post something, you rarely get a reply from a fellow member […] when I reply to somebody’s posts, they tend not to respond to my reply, so that’s a bit demoralising, oh, I reply to you, and that’s it, like, it’s silence afterwards and then it also discouraged me from going around and replying to people’s posts (P1).*

Another participant described the perceived emotional cost involved in responding to others posts, reporting that feeling compelled to provide support for others increased their own distress:

> *“Someone did respond talking about their own experience and… it’s also really sad. I felt I had to go [care] for that person. It added more stress for me”(P4).*

#### 3.3.2 Beliefs and help-seeking

A related finding concerned participants’ own beliefs about what mental health support is for, and who is entitled to access it. This reflected a broader uncertainty surrounding help-seeking thresholds rather than something specific to any one offering. One participant described an implicit threshold for their eligibility for the counselling service, perceiving it as a crisis service rather than a general mental health resource: *“I never would have felt like I was low enough to avail of that service… so I wouldn’t think of it as a general mental health [tool] and more kind of a crisis [resource]” (P5)*.

A number of participants evaluated DMHI offerings in direct comparison to traditional in-person support services. Digital offerings were perceived as potentially useful for basic information gathering but generally characterised by participants as an insufficient substitute for in-person support: *“I think it’s difficult when it’s online […]because it’s very, kind of, anonymous, which has its benefits in a sense, but in the long term, … I think forming a relationship with someone in person would be more peer support than just putting up a message one time” (P3)*.

### 3.4 Implementation process

Within the Implementation Process domain (the activities and strategies used to implement the platform), participants offered actionable recommendations for how the university could approach implementation, focusing on strategic communication channels, optimal timing and sustained visibility over time.

#### 3.4.1 Communication channels

In general, participants evaluated broadcast institutional emails as an ineffective channel for communicating available supports, reporting that they were routinely ignored or deprioritised in favour of direct messages from academic supervisors: *“Anything that’s like the college sending me, I’ll just disregard it”(P11).* Additionally, mental health support information contained within university email was described as poorly positioned at the bottom of the email, which was easily missed or appeared to deprioritise the supports on offer: *“Most university emails, it’ll say at the bottom if you need help or anything like that, it’ll list counselling, GP, all that, but it’s always at the bottom of the email (P8); It’s missed by a lot of us”(P4).* In contrast, the Learning Management System (LMS; the online platform through which students access course materials and notifications) was identified by most participants as the optimal channel for implementation communication due to high daily student engagement: *“The LMS, definitely, because I know myself and most people don’t open emails, whereas if you get a [LMS] notification, you’re going to check. So I think [LMS] would be a good way to get in front of people, and what I mean by ‘in front of people’, it’s where you’re actually going to check”(P9)*.

In-person lecture announcements were also identified as effective implementation touch points, particularly during periods of elevated academic stress such as exam weeks and holiday transitions. This approach was highlighted for its practicality alongside the perceived credibility and trust in the source of the information. High-visibility locations were also proposed by participants as a method of communicating the availability of resources, including screens on campus already used to display information throughout the year, such as exam tips: *“There’s big screens that are coming out of the library, and it shows exam tips, go to this website for exam tips or whatever, stuff like that”(P7).* This example was noted as a positive model by participants, as it combined raising awareness with directing students towards how support could be accessed.

#### 3.4.2 Strategic and sustained promotion

Participants suggested opportunities to enhance the visibility and impact of existing promotion. They reported that displaying multiple posters together limited the visibility of individual messages, suggesting more strategic placement and presentation to maximise engagement: *“Sometimes there’s many posters that they all blend in together. Maybe if it was more information on each thing individually and not just as much all piled together”(P10)*. Physical locations with high dwell time, such as the student health services waiting area, were suggested as more effective placements: *“The student health unit, I remember I was there last year, and I was sitting there for, like, twenty minutes, and I was just staring around, looking at the walls. That would have been a good place to promote it”(P9)*.

Participants also suggested that promotional activity could be more evenly distributed across the academic year, rather than concentrated primarily around orientation. They noted that the volume of information introduced at this initial stage may make it challenging for students to retain details of individual support services, highlighting the value of repeated opportunities to engage with and become familiar with available resources: *“You get told all these things [at orientation], but you’re getting, like, you’re starting so much at the same time, like, you’d forget everything that’s available in the college” (P3).* Repeated, year-round promotion was seen as key to maintaining awareness: *“maybe reiterate it like, in first year classes at the start, maybe middle of semester one, start of semester two, middle of semester two, just, like, reiterate the facilities that are available.” (P6)*.

## 4 Discussion

### 4.1 Principal findings

This study identified a discrepancy between how the platform was positioned and what students valued, as well as the emotional and relational demands of online peer support. Underlying both was the broader challenge of visibility and discoverability of mental health offerings within the university, whether digital or in-person. The platform was perceived to have been promoted primarily as a 24/7 moderated online peer support platform, which meant other available features, including self-paced courses, reflective journaling, and behaviour change supports, received less attention. Once discovered, these self-guided components were more valued by participants than the peer support aspects. Students’ positive response to these self-guided components suggests they may be a key strength that could be emphasised in promotion, rather than positioning the platform primarily around peer support. Where participants did engage with the peer support element, the interactional quality presented additional barriers. In line with previous research, awareness of clinical moderation, once established, increased feelings of safety [11]. However, in the current study, moderator responses were perceived as generic and impersonal, reflecting a tension between consistent, risk-averse moderation and a need for genuine, individualised engagement [11,15]. This is consistent with contemporary evidence that digital peer support is valued within DMHIs when it provides an authentic, relational human touchpoint [20].

Peer reciprocity however was perceived to carry an emotional cost. A lack of response to an authored post was discouraging, while responding supportively to others created a perceived obligation to provide ongoing emotional support, leaving participants feeling distressed. Participants also described the impact of encountering negative content, which reflects previous evidence that online peer interactions can heighten symptom preoccupation and negative social comparison [12]. A related concern, raised by participants and emphasised by our PPI collaborators was the potential for exposure to content involving suicidal ideation to normalise, rather than mitigate, distress among vulnerable users. While Togetherall is clinically moderated, human moderation cannot always identify or respond to distressing content before other users encounter it. This reflects a broader tension within online peer support between preserving users’ autonomy to express themselves openly and protecting others from potentially harmful content [15]. These findings raise questions regarding the scalability of safe online peer support.

Improving the visibility and discoverability of DMHIs emerged as a key priority for supporting their implementation within higher education settings. Awareness of the DMHI was intrinsically tied to awareness of student counselling services, through which the platform was delivered. While this affiliation conferred initial credibility, it inadvertently framed the resource as a targeted crisis intervention rather than an early, preventative support. This delivery pathway created a systemic barrier to reach, reflecting broader implementation research demonstrating that user adoption is enhanced through population-wide dissemination rather than selective delivery via individual services [18].This structural barrier was exacerbated by institutional communication strategies. Participants described promotion as relying heavily on university broadcast emails, where mental health signposting was routinely relegated to the footer, communicating an institutional deprioritisation of these resources. In contrast, the Learning Management System was consistently identified as the most effective channel, reflecting its status as a trusted, daily touchpoint. Awareness of the resource’s existence, however, did not guarantee an understanding of how to access it, presenting a separate barrier reinforced by the reliance on counselling services as the primary entry route [21].

In combination, these findings support the value of centring lived experience expertise throughout the implementation process [21,37], rather than as a retrospective evaluation exercise once a tool has already been deployed [14,22]. Traditional implementation frameworks are predominantly operationalised from the perspective of intermediary implementers, such as university management and clinical leads, rather than the recipients of the innovation [38]. In this study, CFIR 2.0 [23] was used abductively to examine implementation directly through the student perspective. This recipient-centered approach provided insight into nuanced determinants that top-down perspectives may overlook, including complex relational and emotional dynamics around online reciprocity, unclear access routes and perceived ineffective institutional communication channels. It also highlighted the importance of distinguishing between the perspectives of those responsible for delivering an innovation and those expected to engage with it, as their assessments of its accessibility, acceptability and value may differ considerably.

Although CFIR 2.0 was valuable for exploring implementation from the recipient perspective, several findings reported here, particularly the emotional cost associated with peer reciprocity and participants’ own beliefs regarding their eligibility for support, were less well suited to the CFIR 2.0 constructs as currently defined. Within the Individuals domain, the Characteristics subdomain of CFIR 2.0 draws on the COM-B model [39], which proposes that Behaviour arises from the interaction of Capability (psychological and physical capacity), Opportunity (physical and social factors external to the individual) and Motivation (reflective and automatic processes, including emotion). However, these characteristics are defined and coded in relation to fulfilling a role, which does not capture the full breadth of COM-B, including the psychological, emotional and motivational processes that shaped students’ responses to the platform in this study. Damschroder et al. [23] encourage users to add constructs mapped to COM-B where appropriate. Nonetheless, the constructs remain role-relative [23], and extending them to capture recipient-level determinants is likely to depend on the user’s familiarity with behavioural science frameworks such as the TDF [16]. This suggests that recipient-level determinants specific to DMHI features remain under-specified within the current CFIR 2.0 framework and points to a potential need for further conceptual development to account for the distinctive experiences of recipients engaging with DMHIs. The extension constructs developed in this study (**Table 1**) illustrate one way of drawing more fully on COM-B within the Characteristics subdomain beyond role function. Further development and testing of such constructs is a proposed direction for future research.

### 4.2 Student-informed suggestions for future implementation efforts

These findings translate into several practical suggestions for universities implementing digital mental health tools. First, dissemination may be more effective at a campus-wide level rather than through a single clinical department. Delivering a tool exclusively through counselling services narrowed potential reach and inadvertently signalled that it was intended for crisis use only. Second, institutional communication strategies require alignment with students daily routines. The learning management system, identified by participants as a trusted daily channel, is one example. This suggestion reflects previous recommendations to embed digital mental health signposting directly into students’ existing academic workflows, rather than relying on passive broadcast communication [38]. Lecture announcements at points of heightened academic stress and high-dwell-time physical locations represent further, low-cost additions to this strategy [21]. Promotion should be sustained throughout the academic year, rather than concentrated at orientation. Additionally, platform positioning and promotional messaging may require realignment with student priorities. Co-designing promotional campaigns with students may ensure that messaging highlights acceptable features [40] while contextual filtering of Wall content could allow new users to tailor content to their preference before encountering uncurated peer interactions.

Third, institutions may wish to avoid assuming that digital fluency extends to the specific literacy required to engage safely and confidently with mental health platforms. Clear, accessible information on how a tool functions and how data is managed, provided before registration, would be valuable, reflecting broader calls for improved transparency in onboarding across the digital mental health literature [10]. Onboarding could also set clear expectations about peer interaction, including how content is moderated and the reciprocal demands of online peer support. Finally, digital tools may be more effective when they are not isolated within a single clinical service. Clear, bi-directional signposting between digital platforms and in-person services may help address barriers created where a tool’s only known access route runs through a single department. These suggestions are most likely to be realised where lived experience expertise directly informs implementation decision-making throughout to ensure that these strategies remain responsive, grounded, and sustainable over time.

### 4.3 Strengths and limitations

A key strength of this study was its abductive design, which allowed the structure of CFIR 2.0 to organise findings while preserving the flexibility to report determinants the framework does not fully specify. The direct, continuous involvement of PPI collaborators with lived experience expertise throughout data interpretation, rather than at a later consultative stage, further strengthens the depth and trustworthiness of the findings reported. Additionally, all participants accessed the platform prior to interview, ensuring that accounts were grounded in direct experience of the platform. Several limitations should be noted. The sample was drawn from two Irish higher education institutions and was predominantly White Irish and female, which may limit the transferability of findings to more diverse student populations or institutional contexts. As a single case study, findings regarding Togetherall, specific to its peer-support model may not transfer to other DMHI modalities, although determinants relating to awareness, access routes, and institutional communication are likely to apply more broadly. As with any self-selected qualitative sample, participants with stronger views on DMHIs may have been more likely to take part, which should be considered when interpreting the strength of reported barriers and facilitators. Finally, CFIR 2.0 was less well suited to capturing the interactional and emotional dimensions of online peer support, indicating that recipient-level determinants remain under-specified within the current framework. Future research should extend this work across a wider and more diverse range of institutions, and examine whether embedding co-design and lived experience expertise from the outset of implementation measurably improves adoption and sustained engagement.

### 4.4 Conclusion

This study explored student perceptions of the implementation of DMHIs within Irish university settings. Findings indicate that the central barriers to implementation were not primarily related to the quality of resources on offer, but to discoverability, institutional communication, platform positioning, and the psychological safety of peer interaction. Delivering the platform through a broader range of institutional channels, aligning communication with students’ everyday routines, and emphasising the full breadth of what it offers may improve awareness and sustained engagement. These findings are consistent with the view that lived experience expertise should inform implementation strategy directly and from the outset, rather than functioning as a retrospective evaluation exercise. Future implementation efforts may be most effective where institutional readiness and student-informed design are pursued together. These findings will inform the development of a national blueprint for implementing DMHIs in Irish higher education as part of the SMArT-IE project.

## Data Availability

The primary data supporting the findings are presented in the manuscript as participant quotations. Supplementary materials are deposited in the project's OSF repository (https://osf.io/qyeg4/). The interview transcripts are not publicly available due to data protection regulations (GDPR). Controlled access may be granted upon reasonable request to the University of Galway Research Ethics Committee ( or +353 91 495312). Any data sharing is subject to committee review and a formal data use agreement to protect participants' right to confidentiality.

